# Understanding Social Intentions in Parkinson’s Disease: Evidence from Eye Tracking

**DOI:** 10.64898/2026.12.21.26370904

**Authors:** Kathrin Rothermich, Rose Baker-Iyore, Mary Lynn Dawson, Olivia Mather, Deirdre Larsen, Lauren Turbeville, Matthew Walenski, Douglas P. Munoz

## Abstract

**Objective:** Parkinson’s disease (PD) can affect ability to interpret speaker’s communicative intentions, but it remains unclear whether these difficulties are associated with differences in visual attention to social cues. We examined speaker intention interpretation and visual attention during social interactions in individuals with PD and investigated how these measures relate to cognitive functioning.

**Method:** Fourteen individuals with PD and 14 healthy controls viewed 96 videos from the Relational Inference in Social Communication database. The videos depicted literal positive, literal negative, sarcastic, and teasing remarks, and participants judged whether each remark was meant literally while we recorded their eye movements. Participants also completed the Cognitive Linguistic Quick Test and the Geriatric Depression Scale. Data were analyzed with mixed-effects models. We also examined whether eye-movement behavior was associated with accuracy at the trial level.

**Results:** Participants with PD were less accurate than controls for literal negative and teasing remarks. They made fewer fixations to faces, spent less viewing time on faces and more on other parts of the scene, oriented to speakers’ faces more slowly, and switched gaze between speakers less often. Saccade per second and amplitude did not differ between groups. None of the eye-movement measures were significantly associated with accuracy at the trial level, and these associations did not differ significantly between groups. In the PD group, accuracy correlated with attention, memory, visuospatial, and composite cognitive scores, and the group difference in accuracy remained after controlling for cognition and depressive symptoms.

**Conclusions:** Individuals with PD showed difficulties interpreting specific speaker intentions and attended less to faces during dynamic social interactions, despite no significant group differences in overall saccade rate or amplitude. Differences in visual attention were not associated with accuracy at the trial level, suggesting that reduced attention to faces alone may not explain the comprehension difficulties observed in PD. These difficulties may also be related to how individuals with PD integrate and interpret social cues.

## Introduction

Parkinson’s disease (PD) is the second most common neurodegenerative disorder after Alzheimer’s disease, with approximately 90,000 new diagnoses each year in the United States (Parkinson’s Foundation, 2025). PD is characterized by progressive degeneration of dopaminergic neurons in the substantia nigra, which disrupts basal ganglia circuitry and associated motor and cognitive functions (Ramesh & Arachchige, 2023). Although PD is clinically defined by motor signs such as bradykinesia, tremor, and postural instability, non-motor symptoms such as cognitive impairment and depression are common and substantially affect quality of life and social functioning (Hermanowicz et al., 2019; van Uem et al., 2016).

One non-motor domain that has received comparatively little attention is social cognition, particularly the ability to interpret others’ communicative intentions during everyday interactions (Miller, 2017; Yeshua et al., 2026). Successful interpretation of intentions requires listeners to detect social cues in a speaker’s face and voice and to use these cues to infer the speaker’s emotions and intended meaning. This is particularly important when the intended meaning differs from what is literally said, as in irony, sarcasm, or teasing. Interpreting such utterances requires the integration of linguistic information, social context, and nonverbal cues, as well as cognitive abilities such as mentalizing, executive functioning, attention, and working memory (Alonso-Recio et al., 2014; Colman et al., 2011; McNamara et al., 2010; St-Georges et al., 2025). Because these abilities depend in part on fronto-striatal circuits (Chudasama & Robbins, 2006), dopaminergic dysfunction in PD may affect the ability to infer communicative intentions, even when basic language abilities remain intact. There is strong evidence that this process is impaired in PD (Monetta et al., 2009; Tremblay et al., 2012; Vachon-Joannette et al., 2013), and difficulties can appear early in the disease (Slomp et al., 2024). Nevertheless, social cognition is not routinely assessed in clinical care for PD.

The existing literature on social cognition in PD is also inconsistent, for several reasons. First, studies use diverse, overlapping constructs (e.g., theory of mind, emotion recognition, social perception, pragmatic communication) and tasks that differ considerably in their cognitive demands. Second, PD is clinically heterogeneous, and participants differ in disease severity, medication, depressive symptoms, and cognitive status, all of which can affect social-cognitive performance. Third, the relationship between social cognition and general cognition is not straightforward. Mentalizing difficulties are most consistently found in individuals with PD who also show general cognitive impairment, whereas findings in cognitively preserved patients are mixed (Liu et al., 2026). At the same time, Czernecki et al. (2021) found that 20.2% of individuals with early PD showed impaired social cognition despite preserved general cognitive functioning. Pragmatic comprehension difficulties in PD may therefore reflect both domain-general cognitive changes and more specific alterations in social information processing.

Finally, many studies rely on pictures, written stories or vignettes, which do not capture the dynamic integration of verbal and nonverbal cues during natural interactions (Bodden et al., 2010; Montemurro et al., 2019; Roca et al., 2010), and on explicit judgments made after a stimulus has been presented. In previous work using the video-based Awareness of Social Inference Test (TASIT; McDonald et al., 2003), we found that individuals with PD performed comparably to healthy controls when identifying emotions and distinguishing sincere from sarcastic remarks. However, they were less accurate when they had to integrate multiple contextual cues to infer sarcasm or lies, and this difficulty was associated with working memory and executive functioning (Pell et al., 2014). Behavioral accuracy alone cannot show whether such difficulties arise from reduced attention to relevant social cues, from difficulties integrating those cues, or from impaired interpretation of communicative intentions.

To address these questions using a more naturalistic but controlled approach, we developed the Relational Inference in Social Communication (RISC) video database (Rothermich & Pell, 2015). RISC consists of 600 short video interactions between two people that portray four communicative intentions: literal positive, literal negative (blunt), sarcasm, and teasing. Lexical content is matched across corresponding conditions, so that differences in speaker intention are conveyed by prosody, facial expressions, gestures, and body language. RISC is now used for research and clinical work by more than 40 institutions in 11 countries, most often to study social perception, sarcasm, and irony, or for clinical intervention with populations such as autistic adults and people with neurological conditions (Rothermich, Rountree, et al., 2026). Because researchers and clinicians can choose the questions asked after each video, RISC can be adapted to place lower or higher cognitive demands on viewers. Participants can judge whether the speaker meant what they said, as in the current study, or they can be asked to identify the specific intention (Rothermich, Schoen Simmons, et al., 2021), infer the speaker’s belief (Rothermich, Giorio, et al., 2021), rate how the person receiving the remark felt (Rothermich, Rountree, et al., 2026), or judge how polite and appropriate a remark was (Rothermich, Su, et al., 2026).

During these tasks, eye tracking makes it possible to examine how attention is allocated to social cues as an interaction unfolds. Facial expressions, gaze, and gestures provide critical information about a speaker’s intentions, particularly when verbal and nonverbal information does not match (Attardo et al., 2003). Previous eye-tracking studies of social processing in PD have mainly focused on facial emotion recognition, with mixed findings regarding how individuals with PD scan emotional faces (Bek et al., 2020; Ciccarelli et al., 2022; Polet et al., 2022; Waldthaler, Krüger-Zechlin, et al., 2019). For example, Clark et al. (2010) found that, unlike healthy controls, individuals with PD did not adjust their visual scanning patterns depending on the emotion presented. Other findings suggest that differences in attention to specific facial regions may be related to cognitive functioning (Waldthaler, Krüger-Zechlin, et al., 2019). Attention to emotional faces can also be altered even when explicit emotion recognition remains intact (Righi et al., 2023). However, most previous eye-tracking studies have used static facial expressions, and little is known about how individuals with PD attend to social cues during dynamic social interactions, particularly when interpreting nonliteral language. Studies using dynamic facial expressions, which better approximate everyday interactions, have produced mixed results (see Yeshua et al., 2026), but suggest that individuals with PD may need more visual information to identify emotions as expressions unfold (Bek et al., 2020). Interpreting eye-tracking differences in PD is complicated by the fact that the circuits that control where and when we look overlap with those affected by the disease. The basal ganglia control saccade initiation through inhibitory projections to the superior colliculus (Hikosaka et al., 2000), and saccadic slowing, hypometria, and impaired inhibitory control are well documented in PD (Chambers & Prescott, 2010; Chan et al., 2005; Waldthaler, Tsitsi, et al., 2019). Reduced looking at a speaker’s face could therefore reflect altered social attention, altered oculomotor control, or both.

## Current Study

The present study examined pragmatic language comprehension in individuals with PD using RISC videos while recording eye movements. In addition, we investigated whether performance is associated with cognitive functioning and depressive symptoms. We tested three hypotheses. First, we expected individuals with PD to identify speakers’ communicative intentions less accurately than healthy controls, with the greatest difficulty for nonliteral intentions (McNamara et al., 2010; Monetta et al., 2009; Pell et al., 2014). Second, we expected individuals with PD to attend less to faces than healthy controls while viewing the RISC videos (for similar studies see Bek et al., 2020; Waldthaler, Krüger-Zechlin, et al., 2019). To assess whether such differences reflect general oculomotor changes, we also compared overall saccadic behavior and attention to objects and to the remaining video area between groups, although this approach cannot fully separate social-attentional from oculomotor effects. Third, we expected poorer cognitive functioning to be associated with lower accuracy, reflecting the contribution of executive function, attention, and working memory to pragmatic comprehension (McNamara, 2003; Pell et al., 2014; Poletti et al., 2013). As an exploratory analysis, we also examined whether accuracy was related to how participants allocated their visual attention during the interactions and whether this relationship differed between groups.

## Methods

### Participants

A total of 15 individuals with Parkinson’s disease (PD) and 15 age-matched healthy controls (HC) were recruited for this study. Participants with PD were recruited from local neurology clinics and PD support groups, while HCs were recruited from the local community. Participants were native English speakers with no history of other neurological conditions, significant hearing or visual impairments, or psychiatric disorders unrelated to PD. Inclusion criterion for the PD group was a diagnosis of idiopathic PD by a movement disorders specialist. All participants completed testing while in their typical medication “on” state and were instructed to come when in their best state. Participants also completed a bilateral pure-tone hearing screening at frequencies ranging from 500 to 8000 Hz. Hearing sensitivity was quantified using the better-ear pure-tone average (PTA) across 500, 1000, and 2000 Hz. Hearing thresholds did not differ significantly between participants with PD (M = 17.04 dB HL, SD = 13.00) and healthy controls (M = 15.48 dB HL, SD = 9.84) after conducting an independent-samples t-test (t(24.21) = 0.36, p = .724). All but one participant had a PTA of over 40 dB HL (51.7). This participant was in the PD group and used hearing aids during the experiment.

Exclusion criteria for both groups included a history of major psychiatric illness and uncorrected vision or hearing impairments (see screening described above). One participant with PD was excluded from the analysis due to a transplanted cornea, and one HC participant was excluded due to chance-level performance on the behavioral task. While 28 of 29 participants performed significantly above chance (all *p* < .05), HC12 was only at 53.6% accuracy (*p* = .54), and their performance was not significantly above chance. Thus, the analyses were based on 14 participants with PD and 14 healthy controls (HC). The groups did not differ significantly in age or years of education. All participants were native English speakers.

### Cognitive and depression assessment

The Cognitive Linguistic Quick Test (Helm-Estabrooks, 2018) was used to assess general cognitive skills in relation to accuracy on the RISC social perception task. The CLQT was chosen because it assesses five cognitive domains (attention, memory, language, executive functions, and visuospatial skills), including visuospatial and executive skills relevant to social perception, in a single brief session that limits fatigue for participants with PD, and because it has been used to characterize cognitive dysfunction in PD (Parashos et al., 2009). It comprises ten tasks: personal facts, symbol cancellation, confrontation naming, clock drawing, story retelling, symbol trails, generative naming, design memory, mazes, and design generation. We also administered the Digit Span subtest of the Wechsler Adult Intelligence Scale–Fifth Edition (WAIS-5; Wechsler, 2024). Depressive symptoms were assessed using the 15-item Geriatric Depression Scale (GDS, Yesavage & Sheikh, 1986), which consists of yes/no questions about how participants felt over the past week. Total scores range from 0 to 15, with higher scores indicating greater depressive symptom severity. Results for individual participants with PD are shown in Table 1, and group means are shown in Table 2.

**Table 1.** PD patient characteristics and cognitive scores.

|  |  |  |  |  |  |  | CLQT Scores |  |  |  |  |  |  |
|---|---|---|---|---|---|---|---|---|---|---|---|---|---|
| **ID** | **Age** | **Sex** | **Edu** | **Dur** | **H&Y** | **GDS** | **AN** | **ME** | **EX** | **LG** | **VS** | **CD** | **CP** |
| 2 | 65–69 | F | 19 | 3 | 1.0–1.5 | 0 | 193 | 150<sup>*†*</sup> | 33 | 32 | 91 | 13 | 3.8 |
| 3 | 70–74 | M | 21 | 3 | 2.5 | 2 | 151<sup>*†*</sup> | 144 | 31 | 31 | 79 | 13 | 3.8 |
| 4 | 60–64 | F | 17 | 3 | 2.0 | 1 | 97<sup>*‡*</sup> | 165 | 30 | 32 | 71<sup>*†*</sup> | 13 | 3.4<sup>*†*</sup> |
| 5 | 65–69 | M | 17 | 7 | 2.5–3.0 | 2 | 209 | 185 | 34 | 37 | 99 | 13 | 4.0 |
| 6 | 55–59 | F | 17 | 5 | 2.0–2.5 | 3 | 208 | 179 | 35 | 36 | 100 | 12 | 4.0 |
| 7 | 60–64 | F | 14 | 9 | 2.5 | 3 | 193 | 171 | 28 | 33 | 89 | 12 | 4.0 |
| 8 | 55–59 | M | 19 | 14 | 1.0 | 0 | 188 | 165 | 26 | 32 | 88 | 12 | 4.0 |
| 9 | 55–59 | M | 18.5 | 14 | 1.5 | 1 | 181 | 150<sup>*†*</sup> | 26 | 32 | 82 | 12 | 3.8 |
| 10 | 80–84 | M | 14 | 9 | 2.5–3.0 | 2 | 161 | 159 | 22 | 31 | 73 | 12 | 4.0 |
| 11 | 75–79 | M | 21 | 3 | 1.5–2.0 | 5 | 115<sup>*†*</sup> | 142 | 18<sup>*†*</sup> | 29 | 58<sup>*†*</sup> | 9<sup>*†*</sup> | 3.4<sup>*†*</sup> |
| 12 | 70–74 | F | 13 | 2 | 2.5 | 8 | 123<sup>*†*</sup> | 149 | 15<sup>*†*</sup> | 31 | 52<sup>*†*</sup> | 12 | 3.4<sup>*†*</sup> |
| 13 | 60–64 | M | 21 | 14 | N/A | 0 | 197 | 157 | 32 | 29 | 98 | 13 | 4.0 |
| 14 | 70–74 | F | 20 | 1 | 1.0–2.0 | 1 | 207 | 178 | 33 | 35 | 99 | 13 | 4.0 |
| 15 | 75–79 | F | 18 | 4 | N/A | 4 | 174 | 137<sup>*†*</sup> | 28 | 29 | 85 | 11 | 3.8 |

*Note: Sex: M=Male, F=Female, Dur=disease duration (years), HY= Hoehn & Yahr stage (modified; Goetz et al., 2004), GDS= Geriatric Depression Scale, AN= Attention, ME= Memory, EX= Executive Functions, LG= Language, VS= Visuospatial, CD= Clock Drawing, CP= Composite Severity Rating. † = mild impairment, ‡ = moderate impairment (CLQT severity ratings).*

**Table 2.**
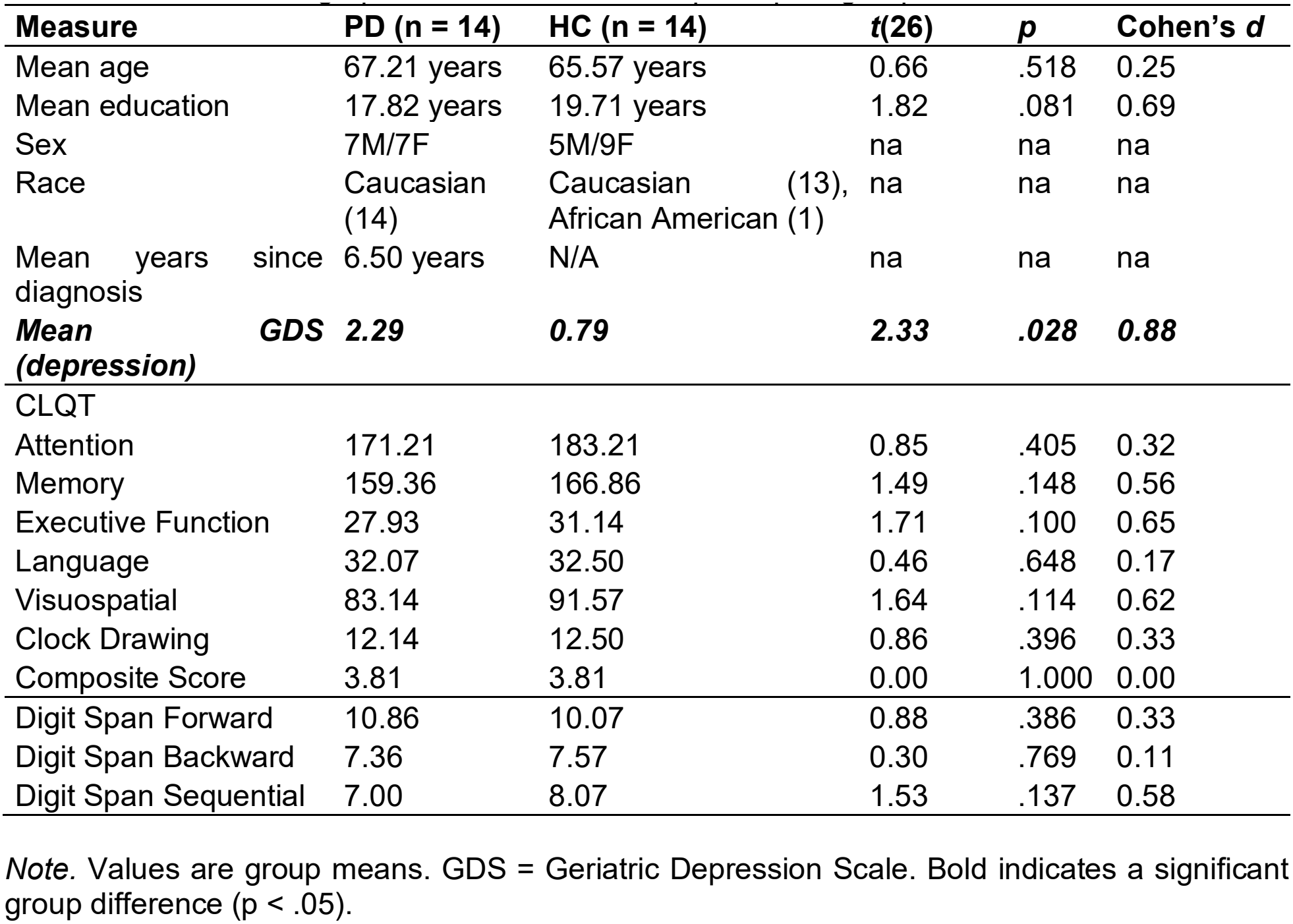
General demographic information for both participant groups.

| **Measure** | **PD (n = 14)** | **HC (n = 14)** | ***t*(26)** | ***p*** | **Cohen’s *d*** |
|---|---|---|---|---|---|
| Mean age | 67.21 years | 65.57 years | 0.66 | .518 | 0.25 |
| Mean education | 17.82 years | 19.71 years | 1.82 | .081 | 0.69 |
| Sex | 7M/7F | 5M/9F | na | na | na |
| Race | Caucasian (14) | Caucasian (13), African American (1) | na | na | na |
| Mean years since diagnosis | 6.50 years | N/A | na | na | na |
| ***Mean GDS (depression)*** | ***2.29*** | ***0.79*** | ***2.33*** | ***.028*** | ***0.88*** |
| CLQT |  |  |  |  |  |
| Attention | 171.21 | 183.21 | 0.85 | .405 | 0.32 |
| Memory | 159.36 | 166.86 | 1.49 | .148 | 0.56 |
| Executive Function | 27.93 | 31.14 | 1.71 | .100 | 0.65 |
| Language | 32.07 | 32.50 | 0.46 | .648 | 0.17 |
| Visuospatial | 83.14 | 91.57 | 1.64 | .114 | 0.62 |
| Clock Drawing | 12.14 | 12.50 | 0.86 | .396 | 0.33 |
| Composite Score | 3.81 | 3.81 | 0.00 | 1.000 | 0.00 |
| Digit Span Forward | 10.86 | 10.07 | 0.88 | .386 | 0.33 |
| Digit Span Backward | 7.36 | 7.57 | 0.30 | .769 | 0.11 |
| Digit Span Sequential | 7.00 | 8.07 | 1.53 | .137 | 0.58 |

*Note.* Values are group means. GDS = Geriatric Depression Scale. Bold indicates a significant group difference (p < .05).

### Pragmatic Task

The pragmatic task consisted of 96 video clips selected from the Relational Inference in Social Communication (RISC) database (Rothermich & Pell, 2015). The RISC videos were recorded with four actors (two female, two male), who portrayed four recurring characters (Lisa, Anna, Paul, and Peter) in 48 scripted scenes and four relationship types: a couple, female friends, colleagues, and a boss and employee. All scenes follow the same structure: one character asks a question, and the other character’s response conveys the target intention. For the current study, we selected 24 items, each combining a scene with one of two relationship types, a couple and female friends. Each item was presented with four intentions, resulting in 96 videos (average length: 7.9 seconds): literal positive, literal negative (blunt), sarcasm, and teasing.

In all videos, the question was identical across intentions, and the responses used the same wording for literal positive and sarcastic remarks, and for literal negative and teasing remarks. For instance, one character offers homemade cookies to another. The recipient responds with a literal positive statement, expressed as a sincere and pleasing opinion (“Mmm, they look so good!”); a sarcastic comment, identical in wording but delivered with a critical tone or facial expression; a blunt negative response, conveyed as a genuine and unfavorable opinion (“Honestly, they don’t look very appetizing”); or a teasing remark, identical in wording to the blunt response but intended to express an opposing, more playful opinion, for example followed by a giggle and the act of picking up a cookie anyway.

In the videos, actors used prosodic cues, facial expressions, gestures, and body language to convey different communicative intentions. For example, blunt negative remarks were typically accompanied by negative vocal and facial expressions, whereas sarcastic remarks were conveyed through changes in prosody, facial expressions, and gestures (Rothermich & Pell, 2015). In its original validation, 31 healthy young adults identified the speakers’ communicative intentions with an overall accuracy of approximately 85% (Rothermich & Pell, 2015).

### Experimental Procedure

Participants were seated approximately 60 cm from a 24-inch LED monitor and viewed 96 videos from the Relational Inference in Social Communication (RISC) database. Each video depicted an interaction between two people: an asker, who asked a question, and a responder, who replied using one of four communicative intentions. After each video, participants answered a yes/no question (“Was the person responding being literal?”) using the keyboard. Videos were presented in four randomized lists that only differed in the order of stimulus presentation. Participants were pseudo-randomly assigned to one list which they completed. After every 12 videos, participants were given the opportunity to take a short break. Stimuli were presented using Experiment Builder software (SR Research). Due to a programming error, the first video was presented four times in most sessions; only its first presentation was included in the analyses.

### Eye-Tracking Setup

Eye movements were recorded using an EyeLink 1000 Plus eye tracker (SR Research) in desktop mount configuration, sampling at 500 Hz from the left eye under binocular viewing. Participants were seated approximately 60 cm from a 24-inch LED monitor (1920 × 1080 pixels, 60 Hz refresh rate), with their head stabilized by a chin and forehead rest. At this distance, the full display subtended approximately 48° × 28° of visual angle. Audio was presented through headphones at a comfortable listening level. Before the experiment, the eye tracker was calibrated using a 9-point calibration procedure, followed by validation, and calibration was accepted when the maximum error was below 1.0°. A drift check was performed before each trial, and recalibration was carried out whenever drift exceeded 2.0°. Stimulus presentation and response collection were controlled by Experiment Builder (SR Research), and the setup followed previous eye-tracking work with the RISC videos (Rothermich, Schoen Simmons, et al., 2021).

### Eye-Tracking Data Analysis

Eye-movement data were extracted using Data Viewer (SR Research). Analyses focused on predefined areas of interest (AOIs), including the faces of the asker and responder, background regions, and objects present in the scene. AOIs were drawn manually in Data Viewer for every experimental trial, using the stimulus list to identify the actors and scene in each video. Elliptical AOIs were placed over each actor’s face, and over task-relevant objects in the scene, such as the plate of cookies shown in. Each video was replayed to check for movement of the actors or objects, and AOIs were repositioned or added as needed so that they continued to cover the relevant region throughout the clip. Face AOIs were then coded as asker or responder according to each speaker’s role in the interaction. A rectangular background AOI covered the full video area. Fixations not assigned to a face or object were coded as falling on the remaining video area, which included the actors’ bodies and hands as well as the scene background. Because the background AOI overlapped with all other AOIs, we considered all AOIs that contained a given fixation and assigned each fixation to one AOI category, prioritizing faces over objects and objects over the background. Fixations outside the video area were classified as off video. Fixations with a duration of 0 ms were removed, and saccades that contained a blink were excluded (8.7% of saccades). Four practice trials were excluded from all analyses.

For each AOI type, we examined the number of fixations, the mean duration of individual fixations, and the proportion of fixation time. Object measures were computed only for trials whose video contained an object AOI. Overall visual scanning was assessed using the saccade rate (number of saccades per second of video) and saccade amplitude. We also calculated the number of gaze switches between the asker and responder to examine how participants distributed their attention across the two communication partners. A gaze switch was defined as a change between the asker’s and the responder’s face on consecutive face fixations; intervening fixations on other regions were ignored. Trials without face fixations were scored as zero switches. First-fixation latency was calculated separately for the asker and responder to examine how quickly participants oriented toward each person in the interaction. Latency was defined as the time from video onset to the start of the first fixation assigned to that face. When a participant was already fixating a face at video onset, latency was scored as 0 ms, and trials on which a face was not fixated were excluded from the latency analysis for that face.

### Statistical Analysis

All analyses were conducted in R (version 4.4.3) using the lme4 (Bates et al., 2015), lmerTest (Kuznetsova et al., 2017), car (Fox et al., 2001), and emmeans (Lenth et al., 2020) packages. Unless stated otherwise, all models included Group (PD, HC), Intention (Literal Positive, Sarcasm, Literal Negative, Teasing), and the Group × Intention interaction as fixed effects, with sum-to-zero contrasts. Random-effects structures for each model are specified below. Effects were tested with Type III Wald χ² tests for generalized linear mixed models and Type III F tests with Satterthwaite degrees of freedom for linear mixed models. Follow-up comparisons tested the group difference within each intention, corrected for multiple comparisons using the Benjamini–Hochberg procedure. We report odds ratios (OR) for accuracy, rate ratios (RR) for count measures, and estimated group differences for continuous measures, each with 95% confidence intervals. For all Poisson models, we checked for overdispersion using the ratio of the Pearson χ² statistic to the residual degrees of freedom; all ratios were below 1 (0.62–0.87), indicating no overdispersion. Alpha was set at 0.05, and all p-values are reported two-tailed. All p values reported for follow-up comparisons and correlations are Benjamini–Hochberg adjusted, except for comparisons between intentions within each group, which were Tukey-adjusted; omnibus tests are reported unadjusted.

#### Accuracy

Trial-level accuracy was analyzed with a mixed-effects logistic regression with random intercepts for participants and items, where items were defined as each scene within each relationship type (e.g., friends, couple; 24 items). Before analysis, trials with response times more than 3 SDs above a participant’s mean were excluded from the behavioral accuracy analyses (46 trials; 1.7% of all trials). These trials were retained for the eye-tracking analyses. Group differences within each intention are reported as odds ratios (HC/PD) with 95% confidence intervals and as model-estimated probabilities of a correct response. To describe the effect of intention within each group, we also compared all pairs of intentions separately for the PD and HC groups.

#### Eye movements

All eye-movement models included Group (PD, HC), Intention (Literal Positive, Sarcasm, Literal Negative, Teasing), and their interaction as fixed effects (independent variables). The dependent variables were measures of overall scanning, attention allocation, orienting, and gaze switching. Overall scanning was measured by the number of saccades and the mean saccade amplitude on each trial. The number of saccades was analyzed with a Poisson generalized linear mixed model with the log of video duration as an offset, so that estimates refer to saccades per second, and saccade amplitude (on trials with at least one saccade) with a linear mixed model, each with random intercepts for participants and items. Attention allocation was measured separately for each AOI type (face, background, object) by three dependent variables, aggregated for each participant and intention: the number of fixations, the mean duration of individual fixations, and the proportion of fixation time. Proportion of fixation time was defined as fixation time on the AOI divided by total fixation time on the trial, including fixations outside the video area, averaged across trials. Number of fixations was analyzed with Poisson generalized linear mixed models, with the log of the number of trials as an offset so that estimates refer to fixations per trial, and fixation duration and proportion of fixation time with linear mixed models, each with a random intercept for participants. To test whether group differences depended on the region viewed, we also fit a combined model for each measure that added AOI type and all of its interactions as fixed effects. These models included random intercepts for participants and for each participant’s AOI type; the model for proportion of fixation time included only the latter, because proportions across AOI types sum to nearly one within each participant. Orienting was measured as first-fixation latency to the asker’s and to the responder’s face, from video onset, on trials where that face was fixated. Each was analyzed with a linear mixed model with random intercepts for participants and videos. Gaze switching was measured as the number of switches between the asker’s and the responder’s faces on each trial, analyzed with a Poisson generalized linear mixed model with random intercepts for participants and videos.

#### Cognition

Pearson correlations between overall accuracy and cognitive measures (CLQT domain and composite scores, Digit Span) were computed separately for the PD and HC groups. As an exploratory analysis, we compared GDS scores between groups with an independent-samples t test and examined the association between GDS scores and accuracy in the PD group. Correlations were corrected for multiple comparisons within each group using the Benjamini–Hochberg procedure. To test whether cognition or depressive symptoms accounted for group differences in accuracy, the composite cognitive score and GDS score (both z-standardized across participants) were added as covariates to the accuracy model. As a robustness check, we also fit a model with GDS as the only covariate.

#### Visual attention and accuracy

As an exploratory analysis, we examined whether accuracy was associated with three eye-movement measures: the proportion of fixation time on faces, gaze switches between speakers per second, and saccades per second. The latter was included as a measure of general visual exploration. For each measure, we calculated the participant’s mean across trials (between-participant component) and the deviation from this mean on each trial (within-participant component). Both components were z-standardized. This allowed us to examine whether participants who generally looked at faces or switched their gaze more often were more accurate, and whether participants were more accurate on trials where their viewing behavior differed from their typical viewing behavior. Separate mixed-effects logistic regression models were fitted for each eye-movement measure, with Group, Intention, and both components of the respective eye-movement measure as fixed effects and random intercepts for participants and items. The Group × Intention interaction was not included because of the small number of incorrect responses in the Literal Negative condition in the HC group (n = 5). Effects were tested using likelihood-ratio tests, and p-values were corrected for multiple comparisons across the three measures using the Benjamini–Hochberg procedure, separately for within- and between-participant effects. Odds ratios are reported per SD increase, with 95% profile-likelihood confidence intervals. We also examined whether the within-participant associations differed between groups and, as a sensitivity analysis, fitted models with by-participant random slopes for the within-participant component.

## Results

### Hypothesis 1: Individuals with PD identify speakers’ communicative intent less accurately than healthy controls, with the greatest difficulty for nonliteral intentions

Overall, participants with PD responded correctly on 82.1% of trials, compared to 89.0% in the HC group. A mixed-effects logistic regression examined whether accuracy differed by Group (PD, HC) and Intention (Literal Positive, Sarcasm, Literal Negative, Teasing). Type III Wald tests showed significant main effects of Group, χ²(1) = 8.48, p =.004, and Intention, χ²(3) = 152.60, p < .001 (see Figure 1), qualified by a significant Group × Intention interaction, χ²(3) = 13.18, p =.004. Averaged across intentions, the odds of a correct response were 2.54 times higher in the HC group than in the PD group (95% CI [1.36, 4.76]). Follow-up comparisons showed that HC participants were more likely than participants with PD to correctly identify Literal Negative intentions (estimated accuracy 99.0% vs. 92.0%; OR = 8.84, 95% CI [2.95, 26.43], p <.001) and Teasing intentions (81.0% vs. 66.5%; OR = 2.14, 95% CI [1.12, 4.11], p =.044). Group differences were not significant for Literal Positive (89.9% vs. 87.2%; OR = 1.32, 95% CI [0.65, 2.67], p =.448) or Sarcasm (95.1% vs. 92.0%; OR = 1.68, 95% CI [0.77, 3.68], p =.262). Within each group, Teasing was identified less accurately than every other intention (all ps ≤ .004, Tukey-adjusted). In the HC group, all four intentions differed from one another (all ps ≤ .028), whereas in the PD group, Literal Positive, Literal Negative, and Sarcasm did not differ from one another (all ps ≥ .134).

**Figure 1.**
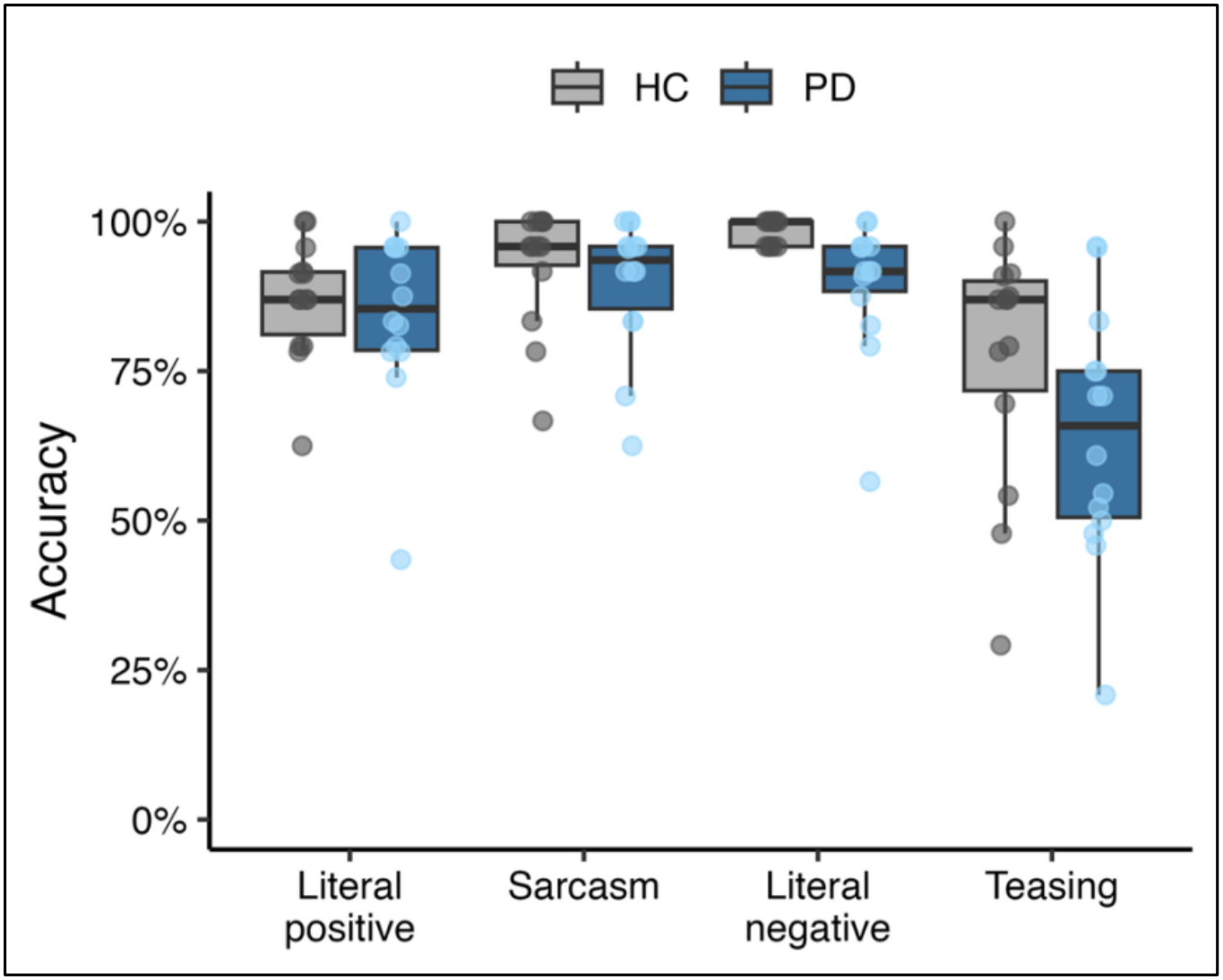
Accuracy in identifying speaker intentions by group and intention. Boxes show the median and interquartile range of participant means; dots show individual participants.

**Table 3.**
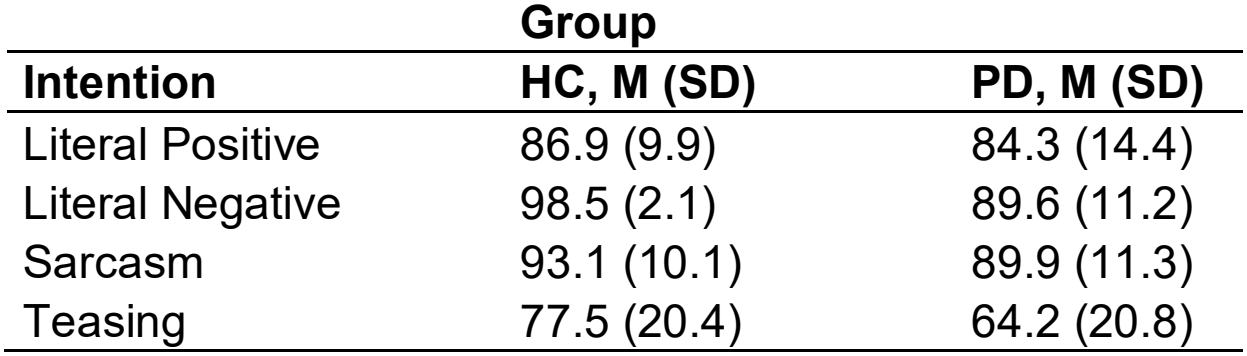
Accuracy (%) by intention and group (participant means and SDs).

|  | **Group** |  |
| **Intention** | **HC, M (SD)** | **PD, M (SD)** |
|---|---|---|
| Literal Positive | 86.9 (9.9) | 84.3 (14.4) |
| Literal Negative | 98.5 (2.1) | 89.6 (11.2) |
| Sarcasm | 93.1 (10.1) | 89.9 (11.3) |
| Teasing | 77.5 (20.4) | 64.2 (20.8) |

### Hypothesis 2: Individuals with PD will attend less to faces than healthy controls while viewing the RISC videos

#### Overall oculomotor behavior

The groups did not differ in saccade rate (saccades per second; χ²(1) = 0.35, p = .556), or saccade amplitude (F(1, 26) = 0.25, p =.619), and neither measure showed a Group × Intention interaction (both ps ≥ .507). Both measures varied with Intention (both ps < .001), and the groups did not differ in any condition (all ps ≥ .74).

**Figure 2.**
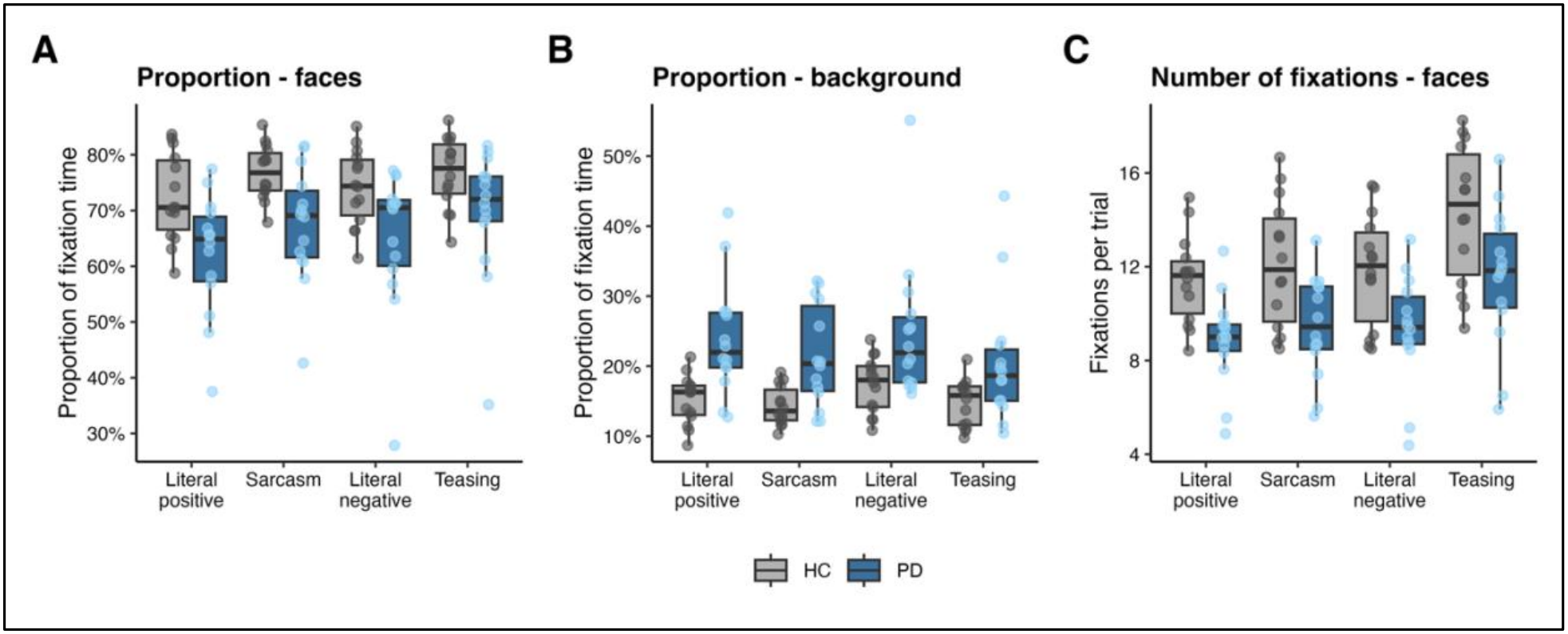
Allocation of visual attention. (A) Proportion of fixation time on faces. (B) Proportion of fixation time on the remaining video area (outside face and object AOIs; includes bodies and hands). (C) Number of fixations to faces per trial. Boxes show the median and interquartile range of participant means; dots show individual participants.

#### Attention to faces

Participants with PD made fewer fixations to faces than HC participants, χ²(1) = 8.50, p =.004. The number of face fixations also varied with Intention, χ²(3) = 272.26, p < .001, but the Group × Intention interaction was not significant, χ²(3) = 2.29, p = .515. HC participants made more face fixations than participants with PD in every condition: Literal Positive (RR = 1.31, 95% CI [1.10, 1.55], p =.006), Sarcasm (RR = 1.29, 95% CI [1.09, 1.54], p =.006), Literal Negative (RR = 1.29, 95% CI [1.08, 1.53], p =.006), and Teasing (RR = 1.25, 95% CI [1.05, 1.48], p =.011). Similarly, participants with PD devoted a smaller proportion of their fixation time to faces (M = 66%) than HC participants (M = 75%), F(1, 26) = 6.71, p = .016, with a main effect of Intention, F(3, 78) = 28.40, p < .001, and no interaction, F(3, 78) = 1.61, p = .193. This difference was significant for Literal Positive (b = 0.103, 95% CI [0.030, 0.176], p =.022), Sarcasm (b = 0.093, 95% CI [0.020, 0.166], p = .022), and Literal Negative (b = 0.091, 95% CI [0.018, 0.164], p =.022), and marginal for Teasing (b = 0.072, 95% CI [−0.001, 0.145], p =.052). In contrast, the mean duration of individual fixations on faces did not differ between groups, F(1, 26) = 1.01, p = .324.

A combined model including all three AOI types confirmed that the group difference depended on the region viewed. The Group × AOI interaction was significant for the number of fixations, χ²(2) = 11.30, p = .004, and the proportion of fixation time, F(2, 78) = 9.46, p < .001, but not for fixation duration, F(2, 52) = 0.28, p = .759. Relative to HC participants, participants with PD shifted fixation time from faces to the remaining video area (Group × AOI contrast, face vs. remaining video area: b = 0.162, p < .001). For the number of fixations, this pattern also varied by intention, Group × Intention × AOI χ²(6) = 16.27, p = .012.

**Figure 3.**
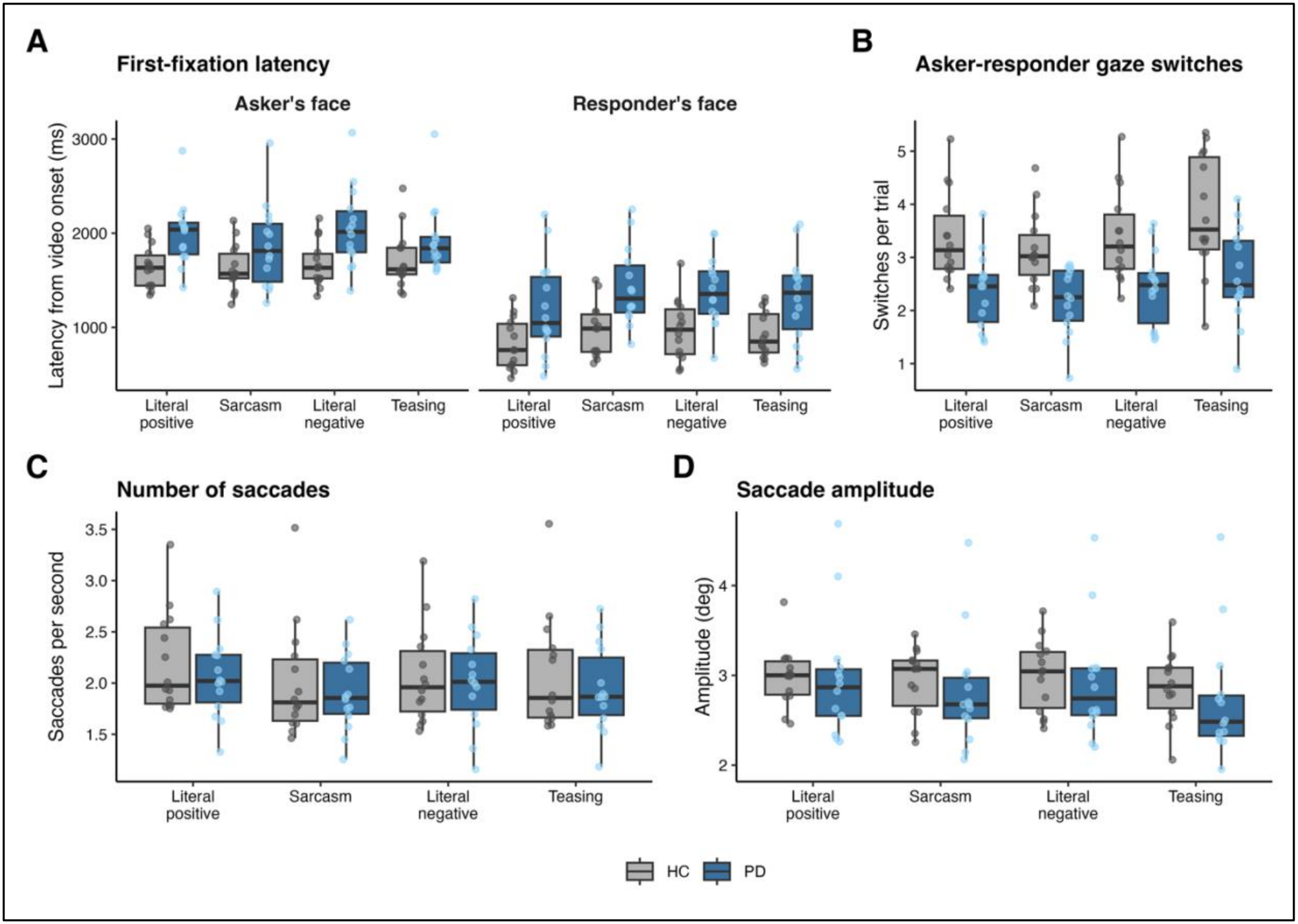
Orienting and scanning behavior. (A) First-fixation latency to the asker’s and responder’s faces, measured from video onset. (B) Number of gaze switches between the asker’s and responder’s faces per trial. (C) rate (saccades per second). (D) Mean saccade amplitude. Boxes show the median and interquartile range of participant means; dots show individual participants.

#### Attention to objects and the remaining video area

Participants with PD devoted a larger proportion of fixation time to the remaining video area (M = 23%) than HC participants (M = 15%), F(1, 26) = 9.34, p = .005, in all four conditions (b = −0.058 to −0.086, all ps ≤.028). The main effect of Intention was significant, F(3, 78) = 10.20, p < .001, and the interaction was not, F(3, 78) = 1.38, p = .256. Fixations on this region were also longer in the PD group, F(1, 26) = 7.74, p = .010, by 50–66 ms on average (all ps ≤ .040). The number of fixations on the remaining video area did not differ between groups overall, χ²(1) = 3.18, p = .075, but the Group × Intention interaction was significant, χ²(3) = 10.99, p = .012: participants with PD made more fixations to this region in the Literal Positive condition (HC/PD RR = 0.77, p = .043) but not in the other conditions (all ps ≥ .131). No group differences emerged for objects in fixation count, fixation duration, or proportion of fixation time (all Group ps ≥.171).

#### Orienting to the speakers

First-fixation latency, measured from video onset on trials where the face was fixated, was longer in the PD group for both the asker, F(1, 27.63) = 6.66, p = .015, and the responder, F(1, 27.45) = 9.24, p = .005. Neither model showed an effect of Intention or a Group × Intention interaction (all ps ≥ .336). Participants with PD reached the responder’s face 387–438 ms later than HC participants in every condition (all ps ≤.012). For the asker, the delay was significant only for Literal Negative (437 ms, 95% CI [151, 723], p = .014); it did not reach significance for Literal Positive (329 ms, p = .052), Sarcasm (254 ms, p =.108), or Teasing (218 ms, p =.141). Descriptively, participants in both groups fixated the responder’s face sooner than the asker’s face. Because the responder appeared on the left side of the screen in most videos, this difference may partly reflect screen position rather than conversational role.

#### Gaze switching between asker and responder

HC participants switched their gaze between the asker and the responder more often than participants with PD, χ²(1) = 13.05, p < .001. Neither the main effect of Intention, χ²(3) = 4.45, p =.216, nor the Group × Intention interaction, χ²(3) = 0.13, p =.989, was significant. The group difference was present in every condition (RR = 1.42– 1.46, all ps ≤.002).

### Hypothesis 3: Cognitive Correlations

Pearson correlations tested whether cognitive functioning was associated with accuracy in identifying speaker intentions, separately for the PD (n = 14) and HC (n = 14) groups, with Benjamini–Hochberg correction for multiple comparisons within each group. In the PD group, higher accuracy was associated with better Memory (r = .70, p = .028), Visuospatial (r = .70, p = .028), Composite (r = .66, p = .033), and Attention scores (r =.62, p = .045). The association with Executive function (r = .59, p = .052) did not survive correction, nor did those with Language, Clock Drawing, or Digit Span (all ps ≥ .091). In the HC group, no correlations survived correction (all p ≥.098). In the PD group, GDS scores were negatively but not significantly associated with accuracy, r(12) = −.50, p = .067.

To examine whether cognitive functioning or depressive symptoms accounted for the group difference in accuracy, the composite cognitive score and GDS score were added as covariates to the accuracy model. The composite cognitive score was a significant predictor of accuracy, χ²(1) = 7.68, p = .006, whereas the GDS score was not, χ²(1) = 0.30, p = .582. The main effect of Group, χ²(1) = 7.78, p =.005, and the Group × Intention interaction, χ²(3) = 13.14, p =.004, remained significant. With covariates, the group difference remained significant for Literal Negative (OR = 8.11, p < .001) but was no longer significant for Teasing (OR = 1.98, p = .061). In a model with GDS as the only covariate, the main effect of Group also remained significant, χ²(1) = 5.01, p = .025.

### Exploratory analysis: Visual attention and accuracy

None of the three eye-movement measures were significantly associated with accuracy within participants. That is, participants were not more accurate on trials where they spent a larger proportion of fixation time looking at faces (OR = 1.05, 95% CI [0.92, 1.19]), switched their gaze more often (OR = 1.04, 95% CI [0.91, 1.20]), or made more saccades (OR = 1.01, 95% CI [0.89, 1.15]) than they typically did (all adjusted ps ≥ .84). Including by-participant random slopes did not substantially change the estimates (ORs = 1.01–1.05). At the participant level, gaze switching rate (OR = 1.35, 95% CI [0.97, 1.90], unadjusted p = .085) and saccade rate (OR = 1.33, 95% CI [0.998, 1.78], unadjusted p = .058) were positively associated with accuracy, although neither association reached statistical significance (both adjusted ps = .13). Average proportion of fixation time on faces was not significantly associated with accuracy (OR = 1.05, 95% CI [0.76, 1.46]). None of the within-participant associations differed significantly between groups (all adjusted ps ≥ .35). Within- and between-participant estimates for all three eye-movement measures are shown in **Supplementary Figure S1**.

## Discussion

In the current study, we examined how adults with PD interpret speaker intentions during dynamic social interactions and how this relates to visual attention. Participants with PD were less accurate than healthy controls for Literal Negative and Teasing interactions, but not for Literal Positive or Sarcasm. They also looked at faces less often, spent more time viewing the remaining video area, fixated the speakers’ faces later, and switched their gaze between speakers less often, while saccade rate and amplitude did not differ between groups. However, none of the eye-movement measures examined at the trial level were significantly associated with accuracy. Accuracy was related to attention, memory, and visuospatial skills and to the composite cognitive score in the PD group, but the overall group difference remained after accounting for cognition and depressive symptoms.

Our **first hypothesis**, that PD subjects identify nonliteral intentions less accurately than healthy controls, was partially supported. Participants with PD were less accurate overall, but this difference depended on intention type. Contrary to our prediction, group differences were not limited to nonliteral intentions: participants with PD were less accurate for Literal Negative and Teasing interactions, whereas Literal Positive and Sarcasm did not differ between groups. The absolute difference was largest for Teasing; for Literal Negative, healthy controls performed near ceiling, so a small absolute difference corresponded to a large difference in odds. Teasing may be particularly difficult because listeners must integrate negative wording with positive facial, prosodic, and contextual cues. Similarly, Pell et al. (2014) found that difficulties in PD emerged when social judgments required the integration of multiple cues. Notably, the Teasing difference no longer reached statistical significance once cognition and depressive symptoms were added to the model, although the estimated effect changed little. The difference for Literal Negative remained significant. Sarcasm, in contrast, is often marked by salient cues such as exaggerated prosody or eye rolling (Attardo et al., 2003; Carr & Williams, 2024), which participants with PD may have been able to use. Thus, our results do not point to a general impairment of nonliteral language in PD. Both Literal Negative and Teasing interactions contained negatively worded statements, whereas Literal Positive and Sarcasm interactions were positively worded. One possibility is that participants with PD had greater difficulty processing negative affective or interpersonal information, consistent with reduced sensitivity to negative emotions in PD (Ciccarelli et al., 2022; Gray & Tickle-Degnen, 2010; Yeshua et al., 2026). However, linguistic valence, emotional valence, and inferential demands were not manipulated independently in the current study, so we cannot determine which of these factors drove the group differences. Social communication difficulties in PD may therefore depend on the specific demands of an interaction rather than reflecting a single, uniformly impaired ability (Yeshua et al., 2026).

Our **second hypothesis**, that individuals with PD would attend less to faces, was supported. Participants with PD made about 20–25% fewer fixations to faces than healthy controls across all four intentions and spent a smaller proportion of their fixation time on faces. This difference was significant for three of the four intentions but did not reach significance for Teasing. The mean duration of individual face fixations did not differ significantly between groups, suggesting that participants with PD looked at faces less often rather than for shorter periods each time. Instead, they devoted a larger proportion of their fixation time to the remaining video area, where their individual fixations were also longer. Because this region included the actors’ bodies and hands, we cannot tell whether this reflects attention to gestures, which also convey intent, or to uninformative parts of the scene. Attention to task-relevant objects did not differ between groups. Participants with PD were also slower to first fixate the speakers’ faces. This delay was consistent for the responder, whose face carries the cues most relevant to the intended meaning, whereas for the asker it was significant only for Literal Negative interactions. Because the responder appeared on the left side of the screen in most videos, and viewers tend to direct their first fixations to the left side of a scene, the faster orienting to the responder than to the asker may partly reflect screen position rather than conversational role. Because PD affects oculomotor control (Chambers & Prescott, 2010), reduced face-directed gaze could reflect a general reduction in visual exploration. However, the groups did not differ significantly in overall saccade rate or amplitude, suggesting that group differences may be related to where participants looked rather than to how much they moved their eyes. Slower orienting to faces may still partly reflect slower saccade initiation. Given the small sample size and the overlap between neural circuits involved in social attention and oculomotor control, we cannot rule out a contribution of more general oculomotor changes.

Gaze switching provided an additional measure of how participants distributed their attention. Healthy controls switched their gaze between the asker and the responder more often than participants with PD across all intentions. Looking back and forth between speakers likely helps viewers integrate information from both communication partners, including how the asker reacts to the responder’s remark (Rothermich, Schoen Simmons, et al., 2021). Similarly, during live conversation, individuals with PD make longer fixations to their partner’s face (Hodgson et al., 2024), a pattern that parallels the reduced gaze switching we observed here. Our findings suggest that such differences also extend to observing interactions between two people. Descriptively, both groups showed similar temporal patterns of attention to the asker and responder, although participants with PD generally spent less time fixating their faces. However, the gaze differences did not mirror the accuracy pattern. Participants with PD looked at faces less often and switched their gaze less often in all four conditions, including Literal Positive and Sarcasm, for which their accuracy did not differ significantly from healthy controls. In addition, participants were not more accurate on trials where they spent more time looking at faces, switched their gaze more often, or made more saccades than they typically did, and these associations did not differ significantly between groups. Thus, reduced attention to faces alone is unlikely to explain the pattern of comprehension difficulties observed in the current study. One possibility is that individuals with PD attend to relevant social cues but have difficulties integrating these cues with linguistic and contextual information to infer the speaker’s intended meaning. This would also be consistent with the association between cognitive functioning and accuracy in the PD group. However, our eye-tracking measures provide information about where participants looked rather than which specific cues they perceived or how they interpreted these cues. At the participant level, individuals who generally switched their gaze more often or made more saccades also tended to be more accurate, although neither association was statistically significant. Because similar patterns were observed for gaze switching and overall saccade rate, it is possible that more active visual exploration, rather than attention to faces specifically, contributes to pragmatic comprehension. This relationship needs to be examined in a larger sample.

Our **third hypothesis**, that poorer cognitive functioning is associated with lower accuracy, was also partially supported. In the PD group, higher accuracy was associated with better attention, memory, and visuospatial skills and with a higher composite score, whereas the association with executive functioning did not survive correction. No correlations survived correction in the healthy control group. These results are consistent with previous work linking social cognition in PD to working memory, executive functioning, and visuospatial skills (Anderson et al., 2013; Kosutzka et al., 2019; McKinlay et al., 2009), and with meta-analytic evidence linking mentalizing to global cognition (Bora et al., 2015; Maggi et al., 2022). The overall group difference in accuracy remained when cognition and depressive symptoms were included as covariates, suggesting that the difficulties observed here are not fully explained by general cognitive status. At the level of individual intentions, however, the difference remained significant for Literal Negative but not for Teasing, and the composite score itself predicted accuracy. In addition, the CLQT composite severity rating has a narrow range (3.4–4.0 in the PD group) and identical group means, so it provides only a coarse index of cognition. This analysis therefore offers limited evidence that the group difference is independent of cognitive status. While depressive symptoms were higher in the PD group, they were not significantly associated with accuracy, although the correlation in the PD group was moderate (r = −.50, p = .067). Because symptom levels were low in both groups, the study may have lacked the power to detect such an association. Previous studies have linked depression to nonliteral language comprehension and social cognition in PD (Poletti et al., 2013; Tremblay et al., 2012), possibly through changes in attention, motivation, or affective processing (Grahek et al., 2019; Weightman et al., 2014).

## Limitations and Future Directions

Several limitations should be considered. First, the sample was small (14 per group), which limits statistical power, particularly for examining individual differences and associations between eye-movement behavior and accuracy at the participant level. Although the trial-level analyses allowed us to examine whether variability in eye-movement behavior within participants was related to accuracy, the number of incorrect responses was relatively small in some conditions. Furthermore, these analyses cannot establish whether differences in visual attention contribute to difficulties with pragmatic comprehension. Future studies could manipulate the availability of specific visual cues to examine their contribution to the interpretation of speaker intentions. The sample was also not diverse: all participants with PD were White, and all participants were native English speakers. Larger and more diverse samples are needed to determine whether the findings generalize. Second, the cross-sectional design cannot show how visual attention and social perception change over the course of PD. Longitudinal studies could examine whether changes in face-directed attention or gaze switching precede more noticeable difficulties in understanding speaker intentions. Third, the remaining video area included the actors’ bodies, hands, and gestures, which also convey speaker intent, and these regions could not be analyzed separately. Future studies should define separate AOIs for the body and hands. Fourth, the CLQT provides only a brief cognitive profile, and a comprehensive neuropsychological assessment would allow a more detailed characterization of cognition, including PD-related mild cognitive impairment. Fifth, anxiety and apathy were not assessed, although both may affect attention, motivation, and social engagement in PD (Pagonabarraga et al., 2015; Schrag & Taddei, 2017). Sixth, the position of the asker and responder on the screen was not counterbalanced, so differences between the two speakers, such as in orienting latency, cannot be separated from left–right viewing biases. Finally, participants judged whether each remark was meant literally rather than identifying the specific communicative intention. Thus, the task assessed sensitivity to literal and nonliteral meaning across different intentions but did not establish whether participants correctly identified the speaker’s specific intention. Future studies will develop designs that test the nuances between intentions more specifically.

## Conclusion

In our sample, PD was associated with differences in both pragmatic comprehension and visual attention during dynamic social interactions. Participants with PD were less accurate for Literal Negative and Teasing interactions, looked at faces less often and later, and switched their gaze between speakers less often, despite no significant group differences in overall saccade rate or amplitude. While accuracy was related to cognitive functioning in the PD group, none of the eye-movement measures examined at the trial level were significantly associated with accuracy. These findings suggest that reduced attention to faces alone may not fully explain the comprehension difficulties observed in PD and that difficulties may also arise when integrating and interpreting social cues. Combining behavioral and eye-tracking measures may help us better understand the changes in social communication associated with PD.

## Data Availability

All data produced in the present study are available upon reasonable request to the authors.

## Ethics Statement

This study was approved by the East Carolina University and Medical Center Institutional Review Board (UMCIRB 17-002405) and conducted in accordance with the Declaration of Helsinki. All participants provided written informed consent before taking part and received $40 for their time.

## AI Use

The authors used Claude Opus 5.5 (Anthropic) to help debug analysis code, improve clarity, and check the manuscript for consistency and reference accuracy. All outputs were reviewed and verified by the authors, who take full responsibility for the content.

## Data and Code Availability

De-identified behavioral and eye-tracking data and analysis code are available from the corresponding author upon reasonable request, subject to institutional review board and participant confidentiality requirements.

## Author Contributions (CRediT)

- Kathrin Rothermich: Conceptualization, Methodology, Formal analysis, Supervision, Project administration, Writing – original draft, Writing – review & editing.
- Rose Baker-Iyore: Investigation, Data curation, Formal analysis, Visualization, Writing – review & editing
- Mary Lynn Dawson: Investigation, Data curation, Writing – review & editing
- Olivia Mather: Investigation, Data curation, Writing – review & editing
- Deirdre Larsen: Resources, Investigation, Writing – review & editing
- Lauren Turbeville: Resources, Writing – review & editing
- Matthew Walenski: Methodology, Writing – review & editing
- Douglas P. Munoz: Methodology, Writing – review & editing

---

**Supplementary Figure S1.**
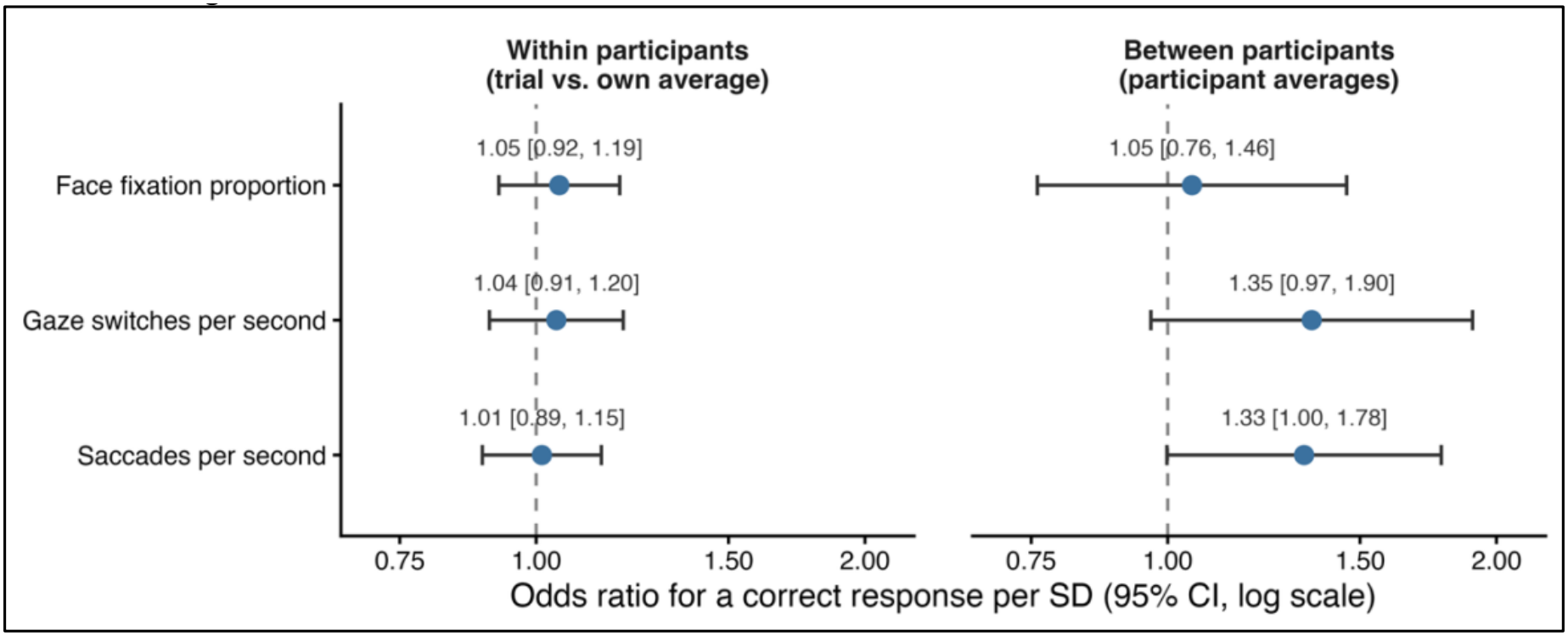
Associations between eye-movement measures and accuracy in interpreting speaker intentions. Within-participant estimates reflect trial-level deviations from each participant’s average eye-movement behavior, whereas between-participant estimates reflect differences in average eye-movement behavior across participants. Points represent odds ratios per standard deviation increase in each measure, and error bars represent 95% confidence intervals. The dashed vertical line indicates an odds ratio of 1. None of the associations reached statistical significance.

